# Temporal Irreversibility Improves EEG-Based Characterization of Brain States after Cardiac Arrest

**DOI:** 10.64898/2026.12.11.26369234

**Authors:** Samuel Borromeo, Yonatan Sanz Perl, Mohammed Nahiyan Mahbub, Yash Sharma, Dragana Manasova, Gustavo Deco, Jacobo D. Sitt, Steven L. Small, Ana Solodkin, Kartavya Sharma

## Abstract

**Objective:** To determine whether temporal irreversibility, a measure of temporal asymmetry in neural dynamics, adds information beyond established EEG measures for identifying and characterizing electrophysiological phenotypes after cardiac arrest.

**Methods:** We retrospectively studied 73 adults not following commands who underwent EEG within the first three post-arrest days. Using unsupervised clustering without outcome information, patients were grouped first using spectral EEG features alone, then after adding complexity and connectivity measures, and finally after adding temporal irreversibility. Bootstrap resampling assessed cluster reproducibility and separation. Stage comparisons used false-discovery-rate adjustment (*P*_adj_). Clinical characteristics and neurological outcomes were examined post hoc.

**Results:** Across the three stages, cluster reproducibility improved, with median adjusted Rand index increasing from 0.484 to 0.505 and 0.571 (*P*_adj_ = 0.002 and < 0.001 for successive comparisons). Cluster separation also improved, with silhouette coefficients increasing from 0.170 to 0.204 and 0.224; both *P*_adj_ < 0.001). Adding temporal irreversibility largely preserved existing patient groupings while helping distinguish two severe phenotypes: one with attenuation, variability, and frequent diffuse anoxic imaging injury; another with high irreversibility, myoclonus, rhythmic/periodic EEG activity, and less frequent diffuse imaging injury.

**Conclusions:** Adding temporal irreversibility improved multidomain EEG cluster robustness, and the resulting phenotypes showed coherent electroclinical differences, supporting its potential biological relevance to post-arrest brain-state characterization.

**Significance:** Temporal irreversibility may add clinically informative context to early quantitative EEG assessment after cardiac arrest and warrants prospective evaluation in relation to neurological recovery.

## 1. Introduction

Prognostication in comatose survivors of cardiac arrest remains a major clinical challenge, particularly in the initial period when decisions regarding continuation of life support and intensity of therapy must be made despite great uncertainty (Wijdicks, 2025). Even with contemporary multimodal assessment, a substantial proportion of patients remain prognostically indeterminate, reflecting in part the biological heterogeneity of post-anoxic brain injury (Lagebrant et al., 2025, Sekhon et al., 2025). This limitation also reflects a broader challenge in neuroscience: linking measurable physiological signals to the neural processes that give rise to consciousness (Provencio et al., 2020, Sharma et al., 2024). Consequently, there is growing interest in moving beyond purely predictive approaches towards a multiscale mechanistic understanding of brain function (Luppi et al., 2021). In this context, electroencephalography (EEG) has emerged as a valuable tool for evaluating macroscale neural dynamics with high temporal resolution and may help resolve the heterogeneous physiological states underlying clinically similar presentations of coma (Sitt et al., 2014).

Spectral organization is the most established quantitative EEG descriptor of post-anoxic brain states (Tenke and Kayser, 2012). Severe corticothalamic disruption typically manifests as background attenuation or low-frequency predominance, whereas theta- and alpha-rich rhythms signal relative preservation of thalamocortical function (Edlow et al., 2021, Forgacs et al., 2017). These spectral patterns correspond to graded differences in frontoparietal cortical metabolism, linking EEG organization to the anterior forebrain mesocircuit and frontoparietal networks implicated in recovery of consciousness (Annen et al., 2023, Schiff, 2023).

Spectral measures alone, however, incompletely characterize electrophysiological brain states. Complementary computational metrics capture other aspects of EEG organization: signal complexity quantifies the diversity and regularity of signal patterns within individual channels, whereas functional connectivity measures statistical dependencies across channels (Chennu et al., 2014, Sarasso et al., 2021, Sitt et al., 2014). These features have supported EEG-based classification of disorders of consciousness (DoC) across independent cohorts (Engemann et al., 2018, Manasova et al., 2026, Sitt et al., 2014) and have shown associations with recovery that complement spectral measures across acute brain injury etiologies (Alkhachroum et al., 2024, Amorim et al., 2023, Xhepa et al., 2026).

One potentially impant feature not explicitly captured by these measures is temporal directionality, i.e., whether neural dynamics differ when observed forward versus backward in time. At equilibrium, transitions between states are balanced by transitions in the reverse direction, a property known as detailed balance. Departures from this balance can make forward and time-reversed activity statistically distinguishable, providing an observable “arrow of time” (Lynn et al., 2021, Seifert, 2012). Such temporal irreversibility in neural recordings distinguishes wakefulness from sleep and anesthesia and can reveal brain-state differences not captured by conventional measures (de la Fuente et al., 2023, Deco et al., 2022). Whether this directional property provides complementary information in acute post-anoxic coma remains unknown.

We hypothesized that temporal irreversibility would add a nonredundant dimension to multidomain EEG characterization of post-anoxic brain states. To test this, we employed an outcome-blind, unsupervised clustering framework in which patients were clustered sequentially using spectral features alone, then with the addition of complexity and connectivity measures, and finally with temporal irreversibility. We expected that incorporating temporal irreversibility would alter electrophysiological state organization and improve robustness of classification clusters. Finally, we examined clinical characteristics and neurological outcomes post hoc to characterize the resulting states.

## 2. Methods

### 2.1 Patient selection and data collection

We retrospectively searched the institutional ICU EEG database at UT Southwestern (2013–2020) using terms related to cardiac arrest and anoxic brain injury to identify eligible patients. Adult patients reported to be unable to follow commands who underwent EEG monitoring through post-arrest day 3 were screened for inclusion. The calendar date of cardiac arrest was designated post-arrest day 0, with subsequent calendar dates designated days 1–3. Clinical variables were extracted in accordance with the revised Utstein 2015 reporting recommendations (Perkins et al., 2015), including demographics, arrest characteristics, neuroimaging, serum biomarkers, targeted temperature management, sedative exposure during EEG, and occurrence of withdrawal of life-sustaining therapy (WLST) for neurological prognosis. Sedative exposure during EEG was recorded from the EEG technical report as a binary variable. Neuroimaging was dichotomized according to the presence of diffuse cerebral edema or diffuse anoxic brain injury in the radiology report. Conventional EEG features used for *post hoc* characterization—including severe background attenuation/suppression, burst suppression, rhythmic/periodic activity, and generalized periodic discharges—were abstracted from the official EEG reports. Neurological outcome was assessed using the Cerebral Performance Category (CPC) scale at hospital discharge, with CPC 1–2 considered favorable. The study was approved by the UT Southwestern Institutional Review Board (STU 02011-072). Informed consent was waived.

### 2.2 EEG preprocessing

EEG was acquired in the ICU using a clinical EEG monitoring system (Nihon Kohden, Japan) with 21 scalp electrodes placed according to the international 10-20 system and sampled at 200 Hz. Pre-processing was performed in MNE-Python 1.7.0 (Gramfort et al., 2013), using procedures adapted from Engemann et al. (2018). Briefly, recordings were high-pass filtered at 1 Hz and notch filtered at 60 Hz, then visually inspected to identify gross nonphysiological and myogenic artifacts. Data were subsequently low-pass filtered at 45 Hz for independent component analysis, which was used to remove ocular, cardiac, and myogenic artifacts. When a post-arrest day contained discontinuous EEG recordings, each recording was preprocessed separately and retained data were then concatenated chronologically within the day. The resulting day-level EEG was low-pass filtered at 30 Hz before quantitative feature extraction. Participants with at least 1 minute of analyzable EEG were retained for analysis; additional preprocessing details are provided in Supplementary Methods S1.

Preprocessing quality was assessed at the participant level to determine whether it differed across final clusters or was associated with quantitative EEG features; metrics and statistical analyses are detailed in Supplementary Methods S1.

### 2.3 EEG feature extraction

EEG features were organized into three domains: spectral, information structure, and temporal asymmetry. Spectral features comprised raw and normalized power spectral density (PSD). Information structure was operationalized by measures of signal-complexity and functional-connectivity. Signal-complexity measures included permutation entropy (PE) and Kolmogorov complexity (Komplexity), and functional connectivity was quantified using weighted symbolic mutual information (wSMI). These measures were selected from a multidimensional EEG-marker framework validated for DoC classification across sites and acquisition protocols and were implemented using the NICE toolbox (Engemann et al., 2018, Sitt et al., 2014). Where applicable, features were computed within delta (1–4 Hz), theta (4–8 Hz), and alpha (8–13 Hz) bands. Separate beta-band features (13-30 Hz) were not analyzed to reduce sensitivity to cranial myogenic contamination, which is prominent in this frequency range and can resemble neural beta activity (Goncharova et al., 2003, Whitham et al., 2007).

Temporal asymmetry in the EEG signals was quantified as temporal irreversibility using the INSIDEOUT framework (Deco et al., 2022). For irreversibility estimation, day-level preprocessed EEG was filtered within each frequency band of interest and linearly detrended, after which principal component analysis (PCA) was performed and the first four component time series were retained. Time-lagged correlations between ordered pairs of components were calculated for the forward and time-reversed signals and converted to mutual-information estimates. Irreversibility was defined as the mean squared difference between corresponding elements of the resulting 4 × 4 forward and time-reversed mutual-information matrices, yielding a single day-level irreversibility value for each frequency band. Higher values indicate greater temporal asymmetry. Details of lag and PCA-dimensionality selection are provided in Supplementary Methods S2.

For each participant, quantitative EEG features were calculated separately for each available post-arrest day. Within each day, channel-level measures were averaged across channels and pairwise connectivity measures across the interaction matrix before temporal summarization by their mean and variance, representing global level and temporal variability, respectively. Irreversibility was calculated directly as a single day-level value for each frequency band. Day-level feature values were averaged with equal weight across available days to yield the participant-level EEG features used in subsequent analyses. The complete measure-by-band specification is provided in Supplementary Table S1.

### 2.4 Unsupervised clustering analysis

To assess how successive EEG feature domains altered patient organization and classification robustness, the same unsupervised clustering pipeline was applied in three stages: spectral features alone, followed by the addition of information-structure features and then temporal-asymmetry features. Clinical characteristics and neurological outcomes were not used to derive the clusters and were examined only after unsupervised cluster assignment.

At each clustering stage, participant-level EEG features were z-score standardized across the cohort. Collinearity of features was assessed with variance inflation factors (VIF) computed among features within their respective domains. Features were removed iteratively; the feature with the highest VIF was dropped and VIFs were recomputed until all features within the stage were below a VIF of 5. Following this, features within each domain were hierarchically clustered using a mutual information distance matrix. Within each feature cluster, the feature with the highest coefficient of determination (R^2^) with the cluster’s first principal component (PC) was retained as its representative. Feature-selection stability was assessed by bootstrap resampling and permutation testing. Tunable parameters—including k for KNN graph construction, the number of PCs retained for clustering, and Leiden resolution—were optimized by grid search, selecting the parameter combination that maximized cluster stability as measured by bootstrap adjusted Rand index (ARI).

For the final three-domain clustering stage, we retained four principal components. Within that eigenspace, a KNN (k = 11) graph was constructed in which nodes represented individual patients and edges connected nearest neighbors based on Euclidean distance in eigenspace. Patient clusters were then identified using the Leiden community-detection with a resolution parameter of 0.8. Leiden clustering was selected because it does not impose spherical cluster geometry or require pre-specification of the number of clusters. Because Leiden cluster labels are arbitrary, clusters were relabeled post hoc in descending order of favorable-outcome frequency to facilitate presentation and Sankey visualization; relabeling did not alter cluster membership.

Clustering robustness was evaluated at each stage using 500 bootstrap resamples of the patient cohort. Standardization and PCA were fitted once to the original cohort at each stage and held fixed during resampling. For each resample, the nearest-neighbor graph was rebuilt and Leiden clustering was repeated. All patients in the original cohort were then assigned to the nearest bootstrap-cluster centroid in PCA space. Agreement between these assignments and the original-sample cluster solution was quantified using the ARI, and cluster separation was assessed using the silhouette coefficient in the original PCA space. The same 500 bootstrap resamples were used across successive stages to enable paired comparisons.

To aid interpretation of the final clustering solution, the retained PC loading matrix was orthogonally rotated using varimax rotation, and the corresponding component scores were transformed using the same rotation. Rotation was applied after clustering and therefore did not alter patient cluster assignments. A random-forest surrogate classifier was then trained on the rotated-component (RC) scores to reproduce the final Leiden assignments. Model performance was evaluated using the weighted one-vs-rest area under the receiver operating characteristic curve (AUC), calculated from out-of-bag predictions. Component contributions to cluster assignment were quantified using Shapley Additive Explanations (SHAP). For each cluster, mean absolute SHAP values were calculated and normalized to sum to 100%, yielding the relative contribution of RC1–RC4 to cluster assignment.

### 2.5 Statistical analysis

Continuous variables were compared using a two-sample t test when normally distributed and the Mann–Whitney U test otherwise, with normality assessed by the Shapiro–Wilk test. Categorical variables were compared using the χ² test. EEG-feature differences across clusters were assessed using the Kruskal–Wallis test, with post-hoc pairwise comparisons performed using the Mann–Whitney U test where indicated. The stability of redundancy-based feature selection was quantified using Jaccard similarity across 500 bootstrap resamples and evaluated against a permutation-derived null distribution generated from 1,000 permutations. Differences in bootstrap ARI and silhouette coefficients between successive clustering stages were evaluated using the Wilcoxon signed-rank test. *P* values from multiple EEG-feature and clustering-stage comparisons were adjusted using the Benjamini–Hochberg false-discovery-rate procedure and reported as *P*_adj_. All tests were two-sided, with *P* < 0.05 considered statistically significant after adjustment where applicable.

## 3. Results

### 3.1 Study cohort and EEG feature set

Seventy-three patients met clinical and EEG-quality criteria for inclusion, of whom 20 (27%) had a favorable neurological outcome at hospital discharge. Clinical, cardiac-arrest, treatment, and EEG-recording characteristics are summarized in Table 1. Twenty-six quantitative EEG features were initially computed across spectral, information-structure, and temporal-asymmetry domains. After redundancy reduction, 19 were retained for dimensionality reduction and clustering (Supplementary Table S1). Feature selection showed bootstrap stability (mean Jaccard similarity index = 0.86) and was significant by permutation testing (*P* = 0.01). The retained feature set included measures from all three EEG domains.

**Table 1.**
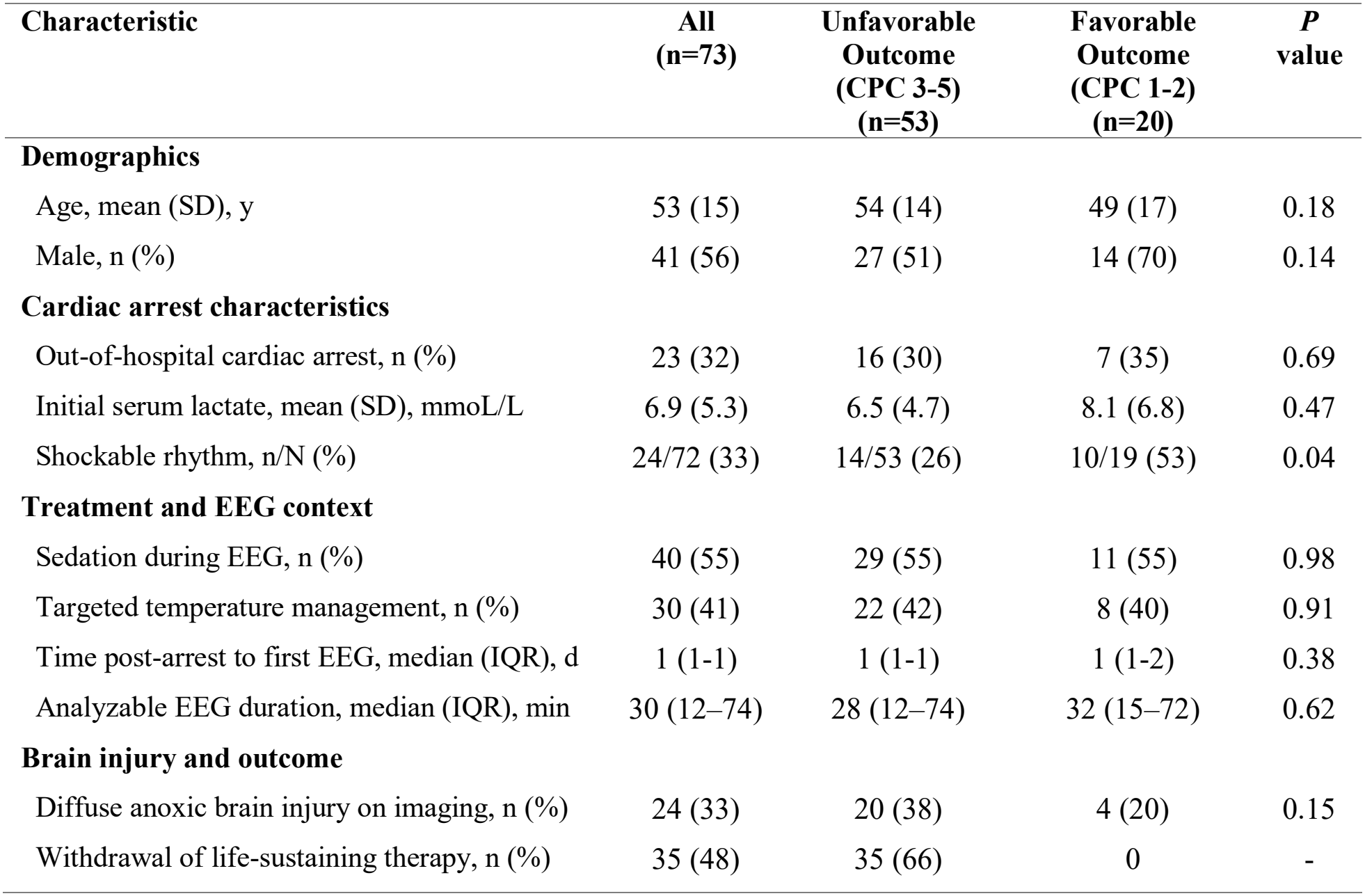
Clinical characteristics of the study cohort stratified by neurological outcome, n=73.

### 3.2 Temporal asymmetry improves clustering robustness

Sequential addition of EEG feature domains significantly improved the robustness and separation of unsupervised patient clusters (Figure 1). Bootstrap reproducibility significantly improved as successive domains were added, with the adjusted Rand index increasing from 0.484 for spectral features alone to 0.505 with information-structure features (*P*_adj_ = 0.002) and 0.571 with temporal asymmetry (*P*_adj_ < 0.001). Cluster separation showed a similar stepwise improvement, with the silhouette coefficient increasing from 0.170 to 0.204 and 0.224, respectively (all *P*_adj_ < 0.001).

**Figure 1.**
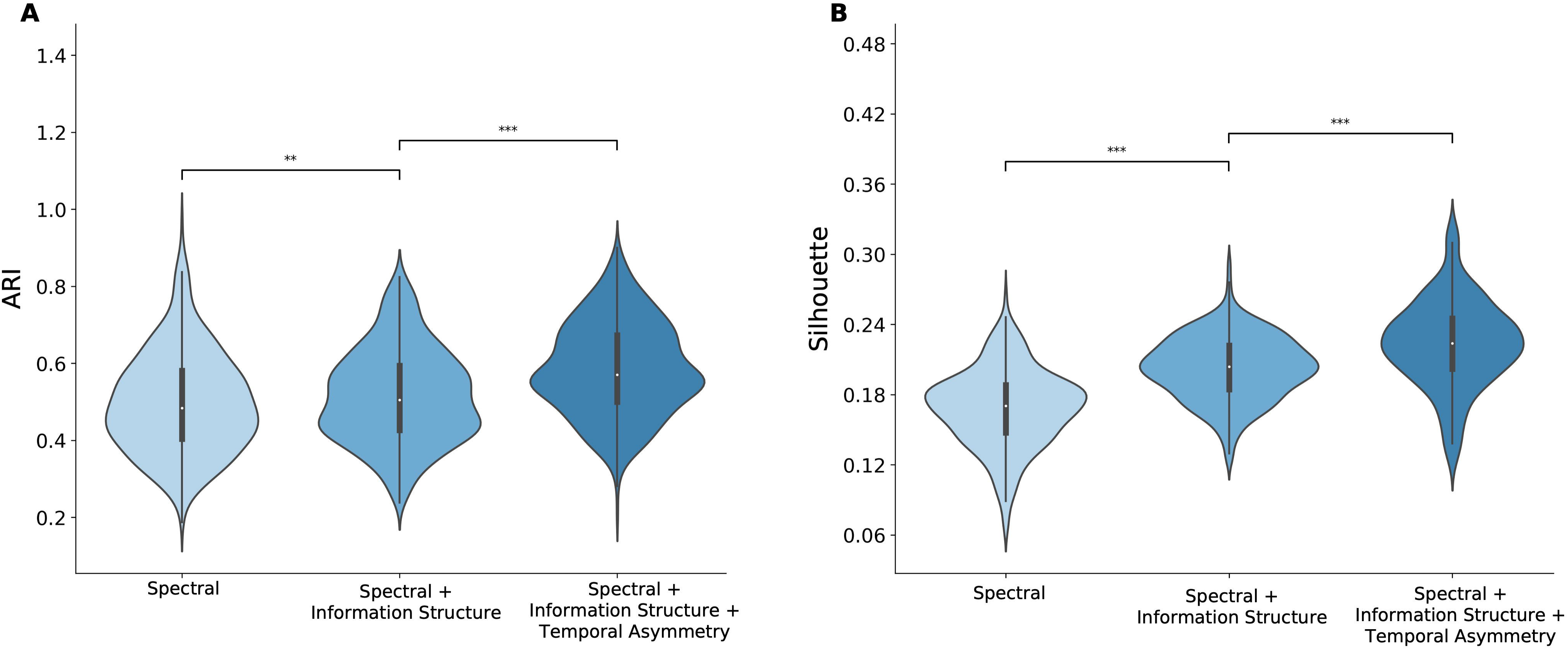
Improved cluster robustness and separation with sequential addition of EEG domains. **(A)** Cluster reproducibility, quantified by the adjusted Rand index (ARI), increased across successive feature domains. Median (interquartile range) ARI values were 0.484 (0.404–0.580), 0.505 (0.427–0.594), and 0.571 (0.500–0.673), respectively. **(B)** Cluster separation, quantified by the silhouette coefficient, increased sequentially from 0.170 (0.148–0.188) to 0.204 (0.184–0.222) and 0.224 (0.202–0.245). Violin plots show distributions across 500 bootstrap resamples; embedded boxplots indicate the median and interquartile range. ** indicates *P*_adj_ < 0.01 and *** indicates *P*_adj_ < 0.001 for successive-stage comparisons.

### 3.3 Electroclinical phenotype of final clusters

Unsupervised clustering based exclusively on quantitative EEG features identified five clusters with distinct electroclinical phenotypes (Figure 2). Because cluster labels were assigned post hoc in descending order of favorable-outcome frequency, favorable outcomes were observed in 50% (10/20) of patients in C0, 38% (5/13) in C1, 19% (3/16) in C2, 15% (2/13) in C3, and 0% (0/11) in C4. Across C0–C2, quantitative EEG profiles showed a graded pattern, with increasing delta predominance and decreasing complexity, entropy, and connectivity from C0 to C2.

**Figure 2.**
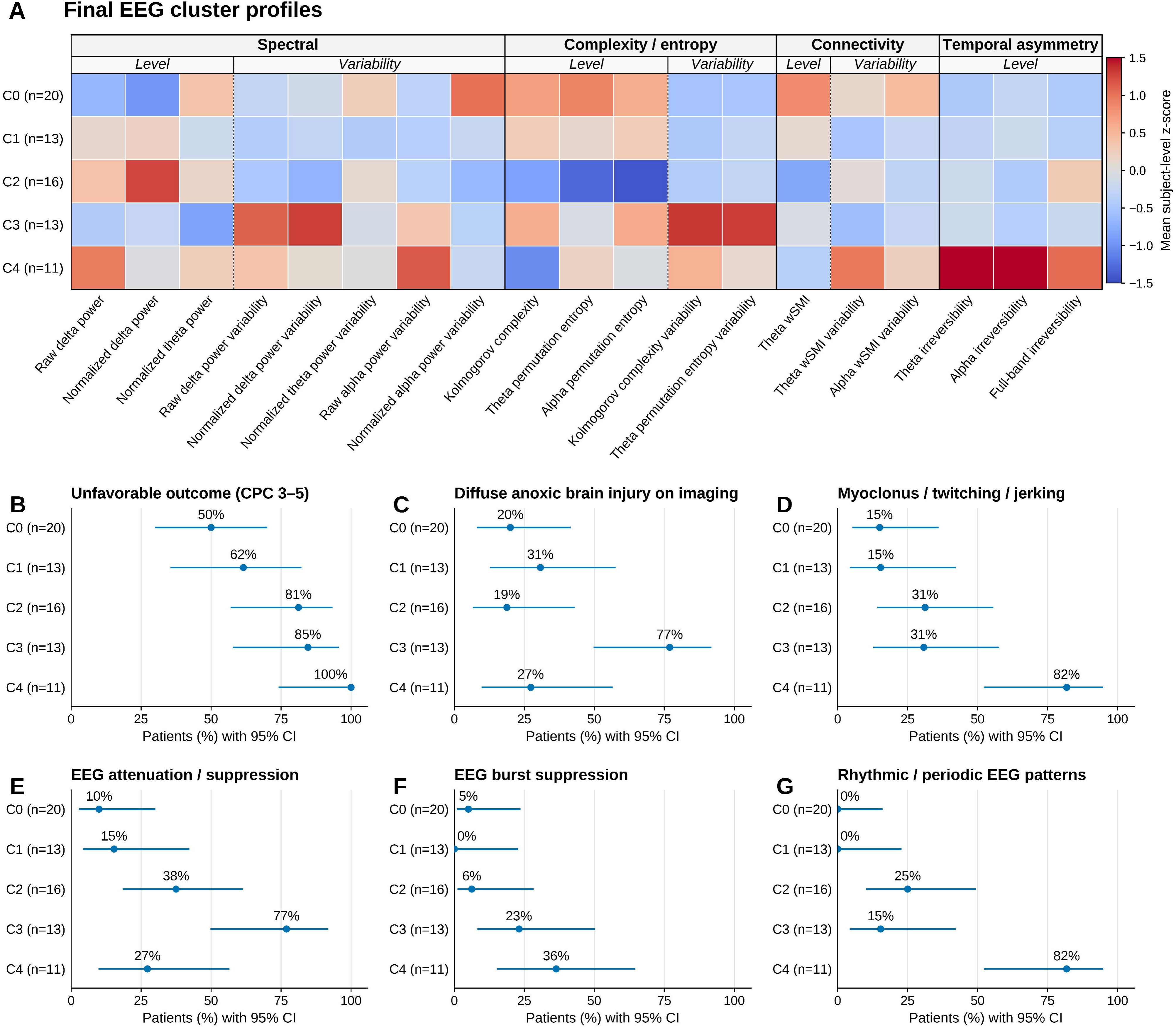
Quantitative EEG cluster profiles and associated clinical, neuroimaging, and conventional EEG characteristics. **(A)** Heat map showing the mean standardized quantitative EEG feature profile for each final cluster. Features are grouped by EEG domain—spectral, complexity/entropy, connectivity, and temporal asymmetry. Within domains, level measures precede variability measures when both are present. Values represent cluster means of subject-level z-scores calculated across the cohort; colors indicate z-scores relative to the cohort mean. **(B–G)** Cluster-wise proportions of post-hoc characteristics not used to derive the unsupervised clusters. Points indicate the proportion of subjects in each cluster and whiskers indicate 95% Wilson confidence intervals. Panels show **(B)** Unfavorable outcome, defined as Cerebral Performance Category 3-5; **(C)** Diffuse anoxic brain injury on imaging; **(D)** Report-documented post-arrest myoclonus, twitching, or jerking; **(E)** EEG background attenuation/suppression; **(F)** EEG burst-suppression; and **(G)** Rhythmic/periodic EEG patterns, including generalized periodic discharges and other recurrent rhythmic or periodic epileptiform patterns identified in the official EEG report. CPC, Cerebral Performance Category; wSMI, weighted symbolic mutual information.

C3 and C4 did not simply extend this graded pattern; but showed distinct profiles of spectral variability and other EEG features. C3 was marked by delta-power and complexity variability, frequent EEG attenuation/suppression, and the highest prevalence of diffuse anoxic brain injury on neuroimaging (77%). In contrast, C4 showed increased raw delta power, prominent alpha-power and connectivity variability, and marked temporal asymmetry, despite a substantially lower prevalence of diffuse anoxic imaging injury (27%). Clinically, C4 was enriched for report-documented post-arrest myoclonus, twitching or jerking (82%) and rhythmic/periodic EEG activity (82%), including generalized periodic discharges in 55%.

Preprocessing quality did not differ across final clusters, and none of the evaluated quality measures were significantly associated with the retained quantitative EEG features after FDR correction (Supplementary Tables S2–S3).

### 3.4 Temporal asymmetry reorganizes severe EEG phenotypes

We next examined how cluster membership changed across the sequential clustering stages (Figure 3). Adding temporal-asymmetry features largely preserved the spectral + information-structure solution. The principal reorganization involved intermediate C4, which split between final C3 and C4, while final C4 also incorporated patients from intermediate C0–C2. Patients who converged on final C4 had higher irreversibility than peers from their respective intermediate clusters who did not enter C4. Heatmaps of the spectral-only and intermediate cluster profiles are shown in Supplementary Figure S1.

**Figure 3.**
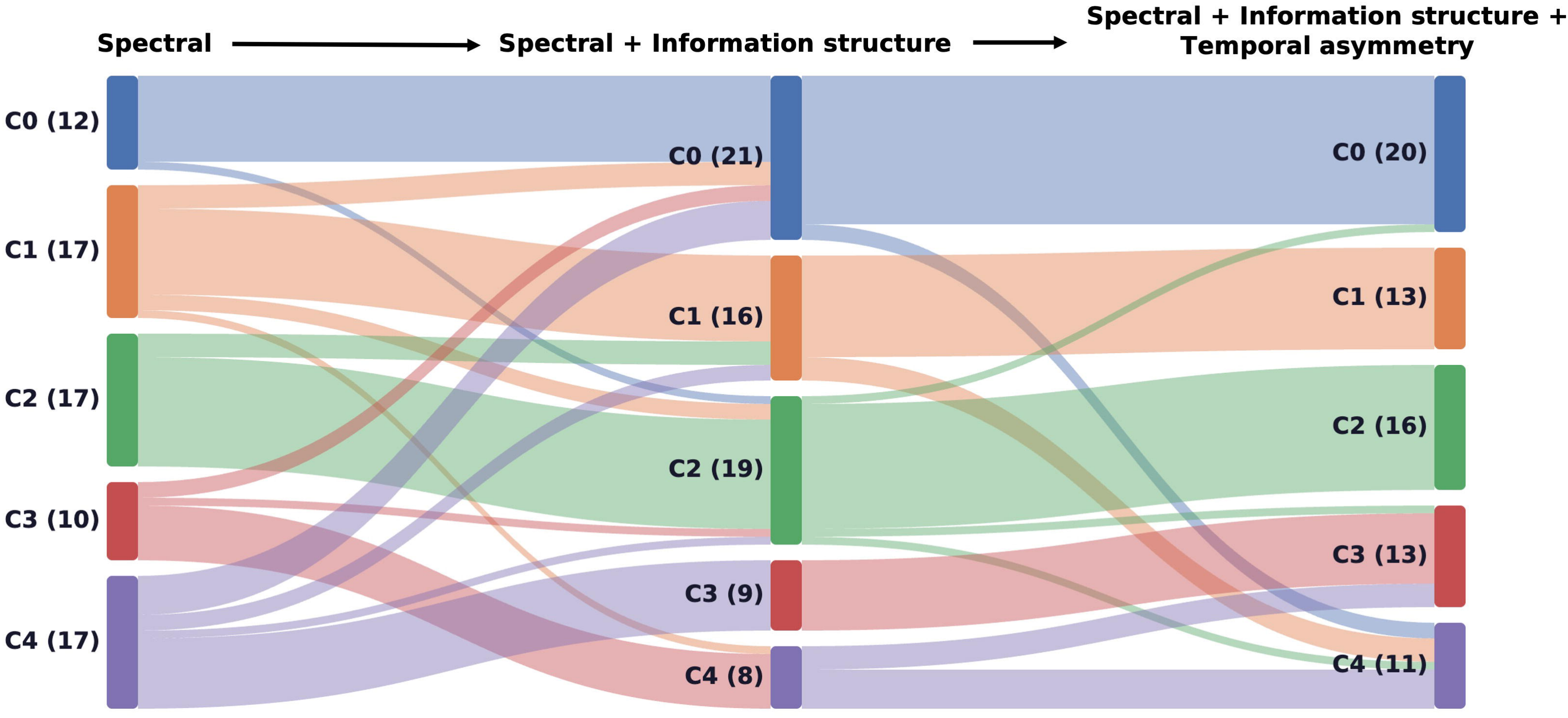
Evolution of EEG cluster membership with sequential addition of feature domains. Sankey diagram showing subject-level transitions across the three sequential clustering stages. Nodes represent clusters at each stage, with height proportional to cluster size; numbers in parentheses indicate the number of subjects. Ribbons connect cluster assignments across successive stages, with width proportional to the number of subjects following each transition. Ribbon colors indicate the source clusters at each transition. Cluster labels are stage-specific and do not imply correspondence across clustering stages.

### 3.5 EEG dimensions underlying final cluster assignment

Because clustering was performed in PCA-reduced feature space, we examined the component loadings to interpret the resulting clusters. The four principal components retained for final clustering explained 64.1% of total feature variance and were orthogonally rotated for *post hoc* interpretation (Figure 4A). Rotated-component 1 (RC1) reflected an inverse pattern between delta power and complexity, entropy, connectivity, and alpha-power variability. RC2 was dominated by variability in spectral power, complexity, and entropy. RC3 was dominated by alpha-, theta-, and full-band irreversibility, with raw delta power loading in the same direction and Kolmogorov complexity in the opposite direction. RC4 was characterized primarily by normalized theta power and theta-related variability measures.

**Figure 4.**
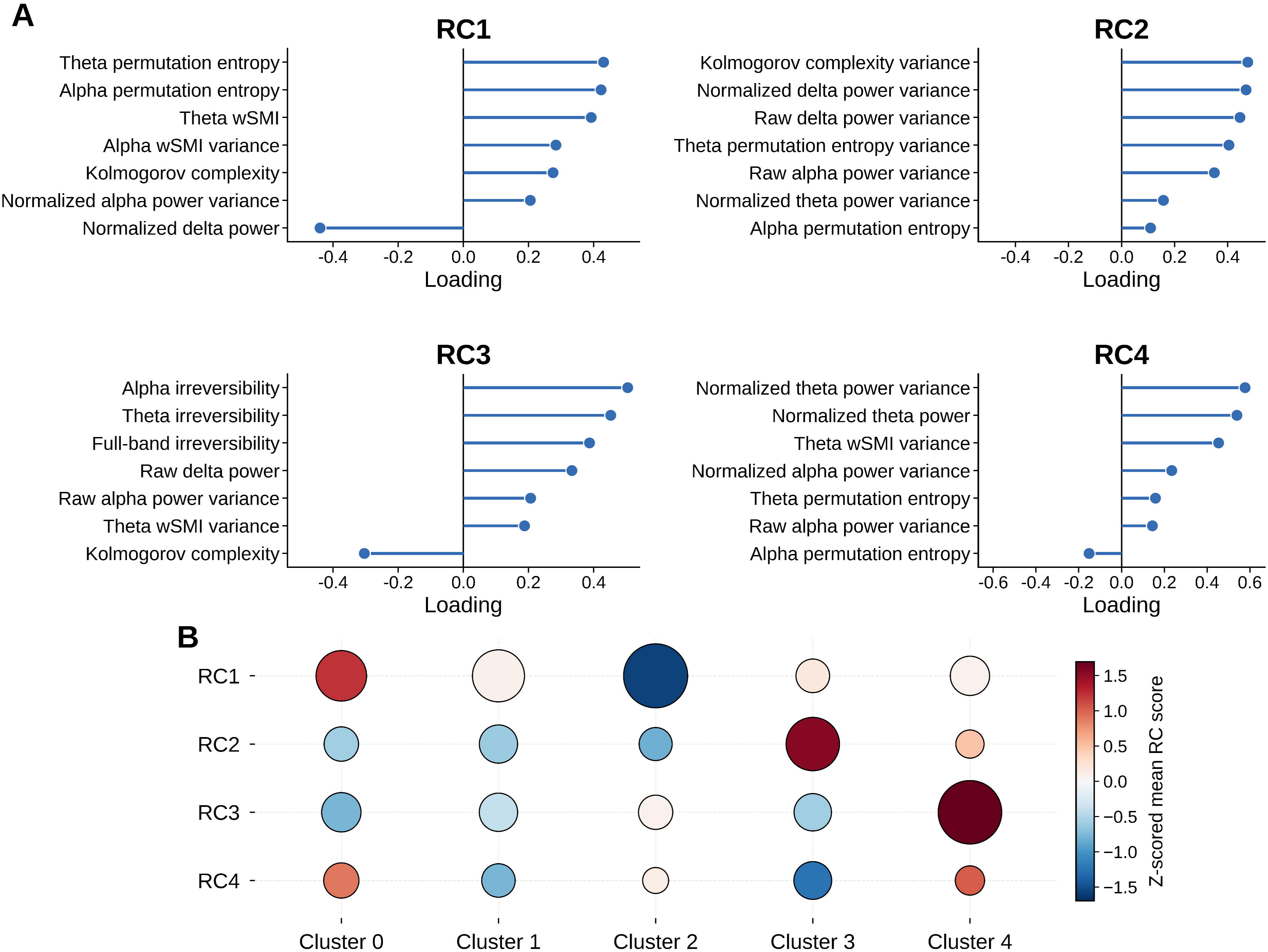
Rotated-component loadings and contributions to final cluster assignment. **(A)** Ranked feature loadings for the four rotated components (RC1–RC4) derived by post-hoc varimax rotation of the principal components retained for final clustering. For each RC, the seven features with the largest absolute loadings are shown; position relative to zero indicates loading direction and magnitude. **(B)** Relative contribution of RC1–RC4 to final cluster assignment, assessed using SHAP analysis of the random-forest surrogate. Larger bubbles indicate greater contributions to identifying patients in each cluster. Colors indicate relatively higher (red) or lower (blue) mean component scores across clusters. SHAP, SHapley Additive exPlanations. wSMI, weighted symbolic mutual information

A random-forest surrogate closely reproduced the final Leiden assignments (weighted one-vs-rest AUC = 0.98). SHAP analysis showed that RC1 contributed most strongly to assignment of C0–C2, whereas C3 was most strongly associated with the variability-dominant RC2 and C4 with the irreversibility-dominant RC3 (Figure 4B). These component-level associations were consistent with the feature-level cluster profiles shown in Figure 2A.

## 4. Discussion

In this study of patients after cardiac arrest, adding temporal irreversibility to an established multidomain EEG model improved the reproducibility and separation of EEG-derived brain-state clusters. Rather than broadly reorganizing the cluster structure, its principal effect was to distinguish two severe phenotypes with contrasting EEG, clinical, and neuroimaging profiles.

The final cluster profiles showed biological coherence with established electrophysiological correlates of recovery from disorders of consciousness. Across C0–C2, increasing delta predominance was accompanied by progressively lower signal complexity, entropy, and functional connectivity, resembling an EEG profile previously associated with more severe impairment of consciousness and unfavorable neurological recovery (Engemann et al., 2018, Forgacs et al., 2017, Sitt et al., 2014). These features are consistent with recovery as a network-level process in which restoration of thalamocortical activity is accompanied by re-emergence of long-range corticocortical interactions and a richer repertoire of cortical dynamics (Carrasco-Gómez et al., 2021, Edlow et al., 2021, Sharma et al., 2024).

Transition and component analyses further clarified the distinction between the two severe phenotypes. Final C4 incorporated patients from several intermediate clusters, and those who converged on C4 had higher irreversibility than peers within their respective intermediate clusters. Consistently, the component analysis associated C4 most strongly with the irreversibility-dominant RC3 and C3 with the variability-dominant RC2.

Post hoc characterization provided additional context for these severe phenotypes. C4 was strongly enriched for myoclonic activity and rhythmic or periodic EEG activity, but neither finding was universal within C4 and both occurred in other clusters. This partial dissociation does not exclude a relationship between irreversibility and these phenomena, but it argues against a simple one-to-one correspondence. Temporal asymmetry may instead capture broader neural dynamics associated with the occurrence of these patterns. This interpretation is consistent with prior work showing that epileptiform activity and post-anoxic myoclonus are heterogeneous and that their significance depends partly on the continuity, complexity, and organization of the surrounding EEG background (Amorim et al., 2023, Dhakar et al., 2018, Elmer et al., 2016). The marked imaging dissociation between the two severe phenotypes provides complementary evidence that C3 and C4 represent different severe post-anoxic states, with diffuse anoxic injury substantially more common in the former. Together, these findings raise the possibility that C3 and C4 reflect distinct dynamical regimes of severe post-anoxic dysfunction—C3 characterized predominantly by attenuation and variability, and C4 by marked temporal asymmetry consistent with stronger non-equilibrium dynamics.

The finding of markedly higher irreversibility in a cluster with uniformly poor outcomes was unexpected, because prior studies have associated greater temporal asymmetry with wakefulness and cognitive engagement. In non-human primate ECoG, irreversibility was higher during wakefulness than during sleep or anesthesia, and human BOLD fMRI studies have similarly shown stronger non-equilibrium signatures during cognitively demanding tasks than at rest (Deco et al., 2022, Lynn et al., 2021, Sanz Perl et al., 2021). However, increased irreversibility has also been reported in pathological states, including Parkinson disease, where it was interpreted as an inefficient non-equilibrium state with impaired network flexibility, and during seizures, where maximal irreversibility was associated with the epileptogenic zone (Sadeghi et al., 2025, Schindler et al., 2016). Together, these observations suggest that greater irreversibility is not inherently adaptive or indicative of preserved brain function; its biological meaning depends on the neural process generating it, as well as the scale and method by which it is measured. In C4, marked irreversibility may therefore represent a pathological form of directional network dynamics rather than physiological preservation.

Methodological differences may also help explain variation across studies. In Parkinson disease, an INSIDEOUT-based resting-state fMRI study reported increased irreversibility, whereas a permutation-based scalp EEG study found reduced irreversibility during eyes-open recordings (Sadeghi et al., 2025, Zanin et al., 2020). More fundamentally, measurement scale itself may alter the amount of non-equilibrium structure that remains observable. Coarse-graining can average over irreversible degrees of freedom and, under some conditions, yield effective macroscopic dynamics that appear to satisfy detailed balance despite persistent non-equilibrium activity at finer scales (Battle et al., 2016, Lynn et al., 2021). Scalp EEG, intracranial ECoG, and BOLD fMRI therefore need not preserve the same magnitude or expression of temporal irreversibility, even when interrogating the same underlying biological system. Lower measured irreversibility may consequently reflect reduced observability of irreversible dynamics rather than an underlying neural system that is closer to equilibrium.

In the present study, interpretation also requires consideration of the properties of scalp EEG and the clinical conditions during recording. Irreversibility was estimated after PCA reduction of the scalp EEG, which may reduce spatial redundancy arising in part from volume conduction, but does not eliminate volume-conduction effects or the spatial mixing inherent to scalp recordings (Tenke and Kayser, 2012). Further, although gross nonphysiological artifact and myogenic components were addressed during preprocessing, residual non-neural contamination cannot be completely excluded, particularly given the enrichment of myoclonus in C4 (Goncharova et al., 2003, Whitham et al., 2007). Beyond technical factors, the neural dynamics themselves may have been influenced by evolving injury and treatment exposure. Recordings occurred within three days post-arrest, a period characterized by potentially evolving hypoxic-ischemic injury, hypothermia administration, and frequent sedation exposure (Nolan et al., 2021). Although sedation exposure was similar (55%) in both outcome groups, differences in dose, timing, clearance, and prior tolerance could not be assessed. Given the reduced irreversibility observed under anesthesia in primate ECoG, sedation may have attenuated temporal asymmetry and obscured its relationship with neurological recovery (Deco et al., 2022). Serial EEG during sedative reduction and neurological recovery will be needed to test this possibility.

Several additional limitations constrain the clinical interpretation of these findings. This was a retrospective, single-center study of 73 patients, and small numbers within individual clusters limit the precision of cluster-specific clinical estimates. The primary aim was to assess the incremental contribution of temporal irreversibility to multidomain EEG characterization rather than establish a fixed five-cluster classification; both this contribution and the electroclinical profiles identified here require confirmation in independent cohorts. Conventional EEG features used for post hoc characterization were abstracted from clinical reports, and uniform application of standardized critical-care EEG terminology across interpreters and over time could not be confirmed (Hirsch et al., 2021). Neurological outcomes were evaluated at hospital discharge rather than post-acute intervals (e.g., 3–6 months). Most critically, withdrawal of life sustaining therapy occurred in roughly two-thirds of patients with unfavorable outcomes. Associations between electrophysiological phenotypes and discharge CPC are therefore susceptible to self-fulfilling prophecy bias. This concern is particularly relevant because adverse clinical and EEG findings that may influence neuroprognostication and withdrawal decisions differed across clusters (Nolan et al., 2021). Although clinical characteristics and outcomes were not used to determine cluster membership, this does not eliminate bias in post hoc outcome associations. Accordingly, these clusters should be interpreted as descriptive electrophysiological states rather than prognostic categories. Finally, because EEG features were averaged across available early post-arrest days, the resulting phenotypes represent an aggregate early-state characterization rather than evolving state transitions.

In clinical terms, these findings suggest two complementary paths forward. One is predictive: future studies should test whether adding temporal irreversibility to established multidimensional EEG approaches improves prediction of neurological recovery beyond existing measures (Alkhachroum et al., 2024, Engemann et al., 2018, van Putten et al., 2026, Xhepa et al., 2026). The other is phenotypic: EEG profiles derived without outcome information could help identify reproducible electrophysiological states and link them to neuroimaging and other markers of underlying brain injury. Serial recordings could then establish whether and how patients move between these states during recovery (Krumm et al., 2026, Manasova et al., 2026). Both applications require validation in larger, independent multicenter cohorts.

## 5. Conclusion

Temporal irreversibility adds a distinct dimension to quantitative EEG phenotyping after cardiac arrest, improving cluster robustness and helping distinguish severe post-anoxic states not fully separated by established EEG measures. Its elevation in a cluster with poor outcomes suggests that greater temporal asymmetry may reflect pathological directional neural dynamics rather than preserved brain function. These findings support further evaluation of whether adding temporal asymmetry to multidimensional EEG models improves assessment of brain state and recovery potential.

## Declarations

### Author contributions

**KS, AS, SB, GD:** Conceptualization and study design. **YS, KS**: Data collection and curation. **SB, DM, YP, JS, KS**: EEG preprocessing and quantitative feature extraction. **KS**: Clinical EEG report review and adjudication. **SB, MM, KS**: Statistical analysis and visualization. **KS, SS, AS**: Supervision. **SB, KS**: Writing—original draft. **AS, JS, SS, YP**: Writing—review and editing. All authors reviewed and approved the final manuscript.

### Data and code availability

Analysis code, including the clustering pipeline and the study-specific adaptation of INSIDEOUT, is publicly available at https://github.com/samborromeo/eeg-irreversibility-cardiac-arrest.git. EEG feature extraction used the publicly available NICE toolbox https://github.com/nice-tools/nice.git (Engemann et al., 2018). De-identified participant-level clinical variables and derived EEG features underlying the reported analyses may be made available by the corresponding author upon reasonable request, subject to institutional approval, applicable privacy requirements, and an appropriate data-use agreement.

### Declaration of generative AI and AI-assisted technologies in the manuscript preparation process

During preparation of this manuscript, the authors used ChatGPT Enterprise (OpenAI), accessed through Mayo Clinic’s institutional workspace, to assist with manuscript editing and stylistic refinement of data visualizations. The authors reviewed and revised the output and verified that the visualizations accurately represented the underlying data. The authors take full responsibility for the content of the published article.

## Data Availability

De-identified participant-level clinical variables and derived EEG features underlying the reported analyses may be made available by the corresponding author upon reasonable request, subject to institutional approval, applicable privacy requirements, and an appropriate data-use agreement.

## Acknowledgement

K.S. was supported by a Trauma Research & Combat Casualty Care Collaborative (TRC4) award, University of Texas System (Agreement no. 175196). The funder had no role in study design, data collection, analysis or interpretation, manuscript preparation, or the decision to submit the manuscript for publication.

## Abbreviations

ARI: adjusted Rand index
CPC: Cerebral Performance Category
DoC: disorders of consciousness
KNN: k-nearest neighbor
PE: permutation entropy
RC: rotated component
SHAP: Shapley Additive Explanations
TTM: targeted temperature management
WLST: withdrawal of life-sustaining therapy
wSMI: weighted symbolic mutual information.

