## Supplementary material for "Temporal Irreversibility Improves EEG-Based Characterization of Brain States after Cardiac Arrest"

**Methods S1. EEG pre-processing**

EEG preprocessing was performed using MNE-Python version 1.7.0. EEG signals were analyzed relative to the native Nihon Kohden system reference (average of C3 and C4), with no additional re-referencing. Electrode locations were assigned using the standard 10–20 montage, and analyses were restricted to 21 scalp EEG channels; auxiliary ECG and EOG channels were retained when available to facilitate artifact identification. A recording segment was defined as a continuous interval of EEG acquisition separated from other recording segments by an interruption in recording.

Each recording segment was first high-pass filtered at 1 Hz using a sixth-order zero-phase Butterworth infinite impulse response (IIR) filter and notch filtered at 60 Hz. The recording was then visually reviewed, with periods containing prominent nonphysiological or myogenic artifact manually marked for exclusion and persistently poor-quality or flat channels designated as bad. Following artifact annotation, the data were low-pass filtered at 45 Hz using an eighth-order zero-phase Butterworth IIR filter for independent component analysis (ICA).

ICA was performed using the extended Infomax algorithm. MNE’s automated detection was used to facilitate identification of candidate ocular, cardiac, and myogenic artifact components, but all components were visually reviewed and exclusions were manually adjudicated. The resulting ICA solution was applied to reconstruct the cleaned EEG signal.

Bad or missing EEG channels were then interpolated using MNE minimum-norm interpolation in accurate mode. Recordings with more than two bad/missing channels were excluded, limiting interpolation to no more than two of 21 scalp channels (< 10%). Cleaned recordings were divided into non-overlapping 1-s epochs, with annotated artifact periods excluded during epoching.

Recording segments were preprocessed and epoched separately and then concatenated chronologically within each post-arrest day. For day-level aggregation, each recording segment was assigned to the calendar day on which it began; segments extending across midnight remained assigned to their start-date day. Participants with at least 1 minute of analyzable EEG in total were retained for quantitative analysis. This minimum duration was consistent with sensitivity analyses from a prior study showing that multidimensional EEG features retained useful information with recording durations of approximately 30 seconds to 3 minutes (Engemann et al., 2018). Within the feature-extraction pipeline, the concatenated day-level EEG was low-pass filtered at 30 Hz using the same eighth-order zero-phase Butterworth IIR filter before calculation of quantitative EEG measures. Day-level values were averaged with equal weight across available post-arrest days so that participant-level features reflected the average daily EEG state rather than being disproportionately influenced by days with longer recording duration.

*EEG recording and preprocessing quality assessment –* Preprocessing quality metrics were computed separately for each recording segment, including the percentage of 1-s epochs rejected, number of missing/bad channels interpolated, number of ICA components removed, and percentage of signal power removed by ICA (defined as the variance of the removed signal relative to the pre-ICA signal outside annotated artifact periods). Because quantitative EEG features were calculated separately for each post-arrest day and then averaged across days, preprocessing quality was summarized using the same hierarchy. Within each day, rejected epochs were pooled across recording segments, while the number of ICA components removed and percentage of signal power removed were averaged across segments with weighting by retained duration. Day-level values were then averaged with equal weight across available days to yield one value per participant. Channel interpolation was summarized according to whether any channel had been interpolated, and total usable EEG was defined as the summed duration of retained epochs across all available days. Participant-level recording and preprocessing characteristics were compared across the five final clusters using Kruskal–Wallis tests; channel interpolation was analyzed separately as a categorical measure. Associations between preprocessing quality metrics and the retained quantitative EEG features were assessed using Spearman correlations with Benjamini–Hochberg false-discovery-rate (FDR) correction (Supplementary Tables S2–S3).

**Methods S2: Temporal Irreversibility Estimation**

*S2.1 Overview* – Temporal irreversibility was quantified using the INSIDEOUT framework described by Deco et al. (2022). The approach is motivated by a statistical-mechanical distinction between equilibrium and non-equilibrium dynamics: at equilibrium, detailed balance is preserved, net transitions between states cancel, and trajectories are statistically reversible in time; when detailed balance is broken, directional transitions emerge, producing an arrow of time (Battle et al., 2016, Lynn et al., 2021, Seifert, 2012). INSIDEOUT operationalizes this principle in brain signals by comparing time-shifted statistical dependencies in the forward and time-reversed directions. Greater distinguishability between the two reflects stronger temporal asymmetry and therefore greater non-reversibility of the underlying dynamics (Deco et al., 2022).

*S2.2 Adaptation and parameter selection for scalp EEG* **–** The original ECoG implementation of INSIDEOUT selected the temporal lag empirically and applied principal component analysis (PCA) before irreversibility estimation. We retained both elements while adapting the framework to 21-channel scalp EEG.

The temporal lag was determined from the native sensor-space signals before PCA reduction. Autocorrelation functions were calculated from the channel-level EEG signals and averaged to obtain a mean autocorrelation curve. The lag at which the mean autocorrelation had sufficiently decayed was selected, yielding *τ* = 18 samples (90 ms at a sampling rate of 200 Hz). This lag was subsequently applied to the PCA-reduced signals.

The original ECoG implementation reduced 128 electrode signals to 10 principal components before irreversibility estimation. For the lower-dimensional scalp EEG data, the number of retained components was instead treated as a tunable parameter of the unsupervised analysis. Candidate PCA dimensionalities were evaluated by propagating the resulting irreversibility features through the clustering pipeline and assessing bootstrap cluster reproducibility using the adjusted Rand index (ARI). The dimensionality yielding the greatest bootstrap reproducibility was selected, resulting in retention of the first four principal components.

*S2.3 Irreversibility estimation –* For each participant, post-arrest day, and frequency band, the day-level preprocessed EEG was band-pass filtered using a second-order zero-phase Butterworth filter, and linearly detrended. PCA was then performed on the 21-channel signals, and the first four component time series were retained. For each ordered pair of components *i* and *j*, the forward time-lagged correlation was calculated between component *i* at time *t* and component *j* at time *t+τ*. The corresponding calculation was repeated after reversing the temporal order of the component time series. Forward and time-reversed correlation coefficients were converted to mutual-information matrices using the Gaussian approximation ${MI}_{ij}=-\frac{1}{2}ln(1-r_{ij}^{2})$, where *r* denotes the corresponding time-lagged correlation coefficient, following Deco et al. (2022). This yielded 4 x 4 forward and time-reversed mutual-information matrices. Temporal irreversibility for each participant-day and frequency band was defined as the mean squared difference between corresponding matrix elements: $I_{\mathrm{irrev}}=\mathrm{mean}_{i,j} \left[ \left( {MI}_{\mathrm{forward},ij}-{MI}_{\mathrm{reversed},ij} \right)^{2} \right].$ Higher values indicate greater aggregate differences between forward and time-reversed temporal dependencies. Day-level values were averaged with equal weight across available post-arrest days to obtain the participant-level irreversibility features used in the primary analysis.

**Supplementary Tables**

**Table S1. Quantitative EEG feature inventory and features retained after redundancy reduction.** Each measure-band-summary combination was calculated separately for each post-arrest day and then averaged with equal weight across available days to yield one participant-level EEG feature. This yielded 26 candidate features, of which 19 were retained after redundancy reduction. Where applicable, channel-level measures were averaged across channels and pairwise measures across channel pairs before temporal summarization; mean represents global level and variance represents temporal variability. PSD, power spectral density; wSMI, weighted symbolic mutual information.

| **Domain** | **Measure** | **Frequency band** | **Candidate summaries generated** | **Summaries retained after redundancy reduction** |
| --- | --- | --- | --- | --- |
| **Spectral** | Raw PSD | Delta (1-4 Hz) | Mean; variance | Mean; variance |
| **Spectral** | Raw PSD | Theta (4-8 Hz) | Mean; variance | *Not retained* |
| **Spectral** | Raw PSD | Alpha (8-13 Hz) | Mean; variance | Variance only |
| **Spectral** | Normalized PSD | Delta (1-4 Hz) | Mean; variance | Mean; variance |
| **Spectral** | Normalized PSD | Theta (4-8 Hz) | Mean; variance | Mean; variance |
| **Spectral** | Normalized PSD | Alpha (8-13 Hz) | Mean; variance | Variance only |
| **Information structure - complexity/entropy** | Komplexity | Broadband (1-30 Hz) | Mean; variance | Mean; variance |
| **Information structure - complexity/entropy** | Permutation entropy | Theta (4-8 Hz) | Mean; variance | Mean; variance |
| **Information structure - complexity/entropy** | Permutation entropy | Alpha (8-13 Hz) | Mean; variance | Mean only |
| **Information structure - connectivity** | wSMI | Theta (4-8 Hz) | Mean; variance | Mean; variance |
| **Information structure - connectivity** | wSMI | Alpha (8-13 Hz) | Mean; variance | Variance only |
| **Temporal asymmetry** | Irreversibility | Full band (1-13 Hz) | Mean only | Mean |
| **Temporal asymmetry** | Irreversibility | Delta (1-4 Hz) | Mean only | *Not retained* |
| **Temporal asymmetry** | Irreversibility | Theta (4-8 Hz) | Mean only | Mean |
| **Temporal asymmetry** | Irreversibility | Alpha (8-13 Hz) | Mean only | Mean |

**Table S2. EEG recording and preprocessing characteristics across final EEG clusters.**

| **Measure** | **All (n = 73)** | **C0 (n = 20)** | **C1 (n = 13)** | **C2 (n = 16)** | **C3 (n = 13)** | **C4 (n = 11)** | **P** | **ε²** |
| --- | --- | --- | --- | --- | --- | --- | --- | --- |
| Recording segments per participant, n | 2.0 [1.0–6.0] | 2.5 [1.0–6.0] | 1.0 [1.0–3.0] | 2.5 [1.0–6.0] | 2.0 [1.0–4.0] | 4.0 [3.0–8.5] | 0.17 | 0.04 |
| Recording days per participant, n | 1.0 [1.0–2.0] | 1.5 [1.0–2.0] | 1.0 [1.0–2.0] | 1.0 [1.0–2.0] | 1.0 [1.0–2.0] | 2.0 [1.0–3.0] | 0.50 | 0.00 |
| Recorded EEG duration, h | 0.58 [0.33–1.33] | 0.62 [0.33–1.42] | 0.53 [0.33–1.33] | 0.38 [0.29–1.25] | 0.67 [0.33–1.21] | 1.33 [0.49–2.31] | 0.53 | 0.00 |
| Total usable EEG, min | 29.8 [11.8–74.4] | 28.7 [14.7–71.9] | 31.5 [9.2–71.1] | 19.4 [9.1–44.3] | 36.8 [15.8–60.4] | 53.6 [15.9–126.6] | 0.62 | 0.00 |
| Usable EEG per recording day, min | 18.2 [9.2–39.9] | 17.7 [11.9–31.0] | 19.0 [9.0–56.6] | 12.7 [6.6–26.8] | 26.6 [11.3–39.9] | 26.8 [10.7–48.9] | 0.55 | 0.00 |
| Epochs rejected, % | 10.2 [2.0–37.4] | 21.4 [6.4–38.2] | 32.0 [6.5–58.7] | 30.3 [5.0–47.4] | 2.6 [1.0–8.1] | 3.9 [1.8–8.0] | 0.07 | 0.07 |
| ICA components removed, n | 1.1 [0.0–2.0] | 1.0 [0.0–2.0] | 0.8 [0.0–2.0] | 1.4 [0.1–2.2] | 1.5 [0.0–1.8] | 1.1 [0.2–2.0] | 0.92 | 0.00 |
| Signal power removed by ICA, % | 1.7 [0.0–7.8] | 3.5 [0.0–8.2] | 0.5 [0.0–7.2] | 5.4 [0.2–9.7] | 1.1 [0.0–10.2] | 0.2 [0.0–1.8] | 0.55 | 0.00 |
| Any channel interpolated, n (%) | 6 (8%) | 4 (20%) | 0 (0%) | 1 (6%) | 1 (8%) | 0 (0%) | 0.22 | — |

Values are median [interquartile range] across participants unless otherwise indicated. Analysed data: 262 recording segments (122 patient-days; 338 h recorded, 249 h retained). Across participants, 1–14 recording segments and 1–4 post-arrest days contributed to the analysis; total usable EEG ranged from 1.15 to 3491 min.

Recording segments were first combined within each post-arrest day, and day-level values were then averaged with equal weight across available days to mirror quantitative EEG feature computation. Percentage of rejected epochs was pooled within day; ICA components removed and signal power removed by ICA were averaged across recording segments with weighting by retained duration. Total usable EEG represents the summed duration of retained 1-s epochs across all available days, whereas usable EEG per recording day represents the mean retained duration across a participant’s available days. Signal power removed by ICA was defined as the variance of the signal removed by ICA relative to the pre-ICA signal outside annotated artifact periods.

P: Kruskal-Wallis test across 5 clusters; ε²: Kruskal-Wallis effect size, negative estimates reported as 0.00. Interpolation compared with a permutation χ² test. ICA, independent component analysis. **No preprocessing-quality metric differed significantly across clusters.**

**Table S3. Associations between preprocessing quality metrics and retained quantitative EEG features.** Values are Spearman ρ with *P*_adj_ values in parentheses; ρ is a dimensionless rank-correlation coefficient. Units in the column headings refer to the underlying preprocessing-quality metrics.

| **EEG feature** | **Total usable EEG duration, min** | **Epochs rejected, %** | **Signal power removed by ICA, %** |
| --- | --- | --- | --- |
| **Spectral power** | | | |
| Raw delta power | 0.05 (0.85) | 0.23 (0.59) | -0.32 (0.38) |
| Raw delta power - variance | 0.17 (0.59) | -0.10 (0.73) | 0.05 (0.85) |
| Normalized delta power | -0.21 (0.59) | 0.19 (0.59) | -0.01 (0.94) |
| Normalized delta power - variance | 0.11 (0.73) | -0.08 (0.79) | 0.08 (0.79) |
| Normalized theta power | 0.18 (0.59) | 0.04 (0.86) | -0.09 (0.76) |
| Normalized theta power - variance | 0.03 (0.90) | -0.06 (0.85) | -0.12 (0.69) |
| Raw alpha power - variance | 0.21 (0.59) | -0.15 (0.64) | 0.10 (0.76) |
| Normalized alpha power - variance | 0.23 (0.59) | 0.10 (0.73) | 0.05 (0.85) |
| **Complexity / entropy** | | | |
| Kolmogorov complexity | 0.00 (0.98) | -0.16 (0.59) | -0.01 (0.97) |
| Kolmogorov complexity - variance | 0.18 (0.59) | -0.13 (0.67) | 0.03 (0.90) |
| Theta permutation entropy | 0.10 (0.73) | -0.08 (0.79) | -0.06 (0.82) |
| Theta permutation entropy - variance | 0.06 (0.82) | -0.13 (0.69) | -0.08 (0.79) |
| Alpha permutation entropy | -0.05 (0.85) | -0.06 (0.82) | -0.01 (0.94) |
| **Connectivity** | | | |
| Theta wSMI | 0.17 (0.59) | -0.22 (0.59) | -0.12 (0.73) |
| Theta wSMI - variance | 0.16 (0.59) | -0.18 (0.59) | -0.11 (0.73) |
| Alpha wSMI - variance | 0.20 (0.59) | -0.08 (0.79) | 0.02 (0.94) |
| **Temporal asymmetry** | | | |
| Theta irreversibility | 0.16 (0.59) | -0.17 (0.59) | 0.10 (0.73) |
| Alpha irreversibility | 0.03 (0.90) | -0.03 (0.90) | -0.14 (0.64) |
| Full-band irreversibility | 0.06 (0.82) | -0.28 (0.48) | 0.14 (0.64) |

Spearman correlations were calculated at the participant level (n = 73) between each of 19 retained EEG features and total usable EEG duration, percentage of epochs rejected, and percentage of signal power removed by ICA. *P* values were adjusted across all 57 correlations using the Benjamini-Hochberg procedure. **No association remained significant after FDR correction (all *P*_adj_ >= 0.38; maximum |ρ| = 0.32).** ICA, independent component analysis; wSMI, weighted symbolic mutual information.

**Supplementary Figures**

**Figure S1. Spectral-only and spectral + information-structure cluster profiles.** Heat maps show the mean standardized quantitative EEG feature profiles for clusters at two sequential clustering stages: spectral features alone (left) and spectral + information structure (right). Within each panel, columns represent stage-specific clusters and rows represent quantitative EEG features. Values are cluster means of subject-level z-scores calculated across the cohort; colors indicate z-scores relative to the cohort mean. Features are grouped by EEG domain, with level measures followed by corresponding variability measures. Cluster labels are stage-specific and do not denote equivalent clusters across stages.

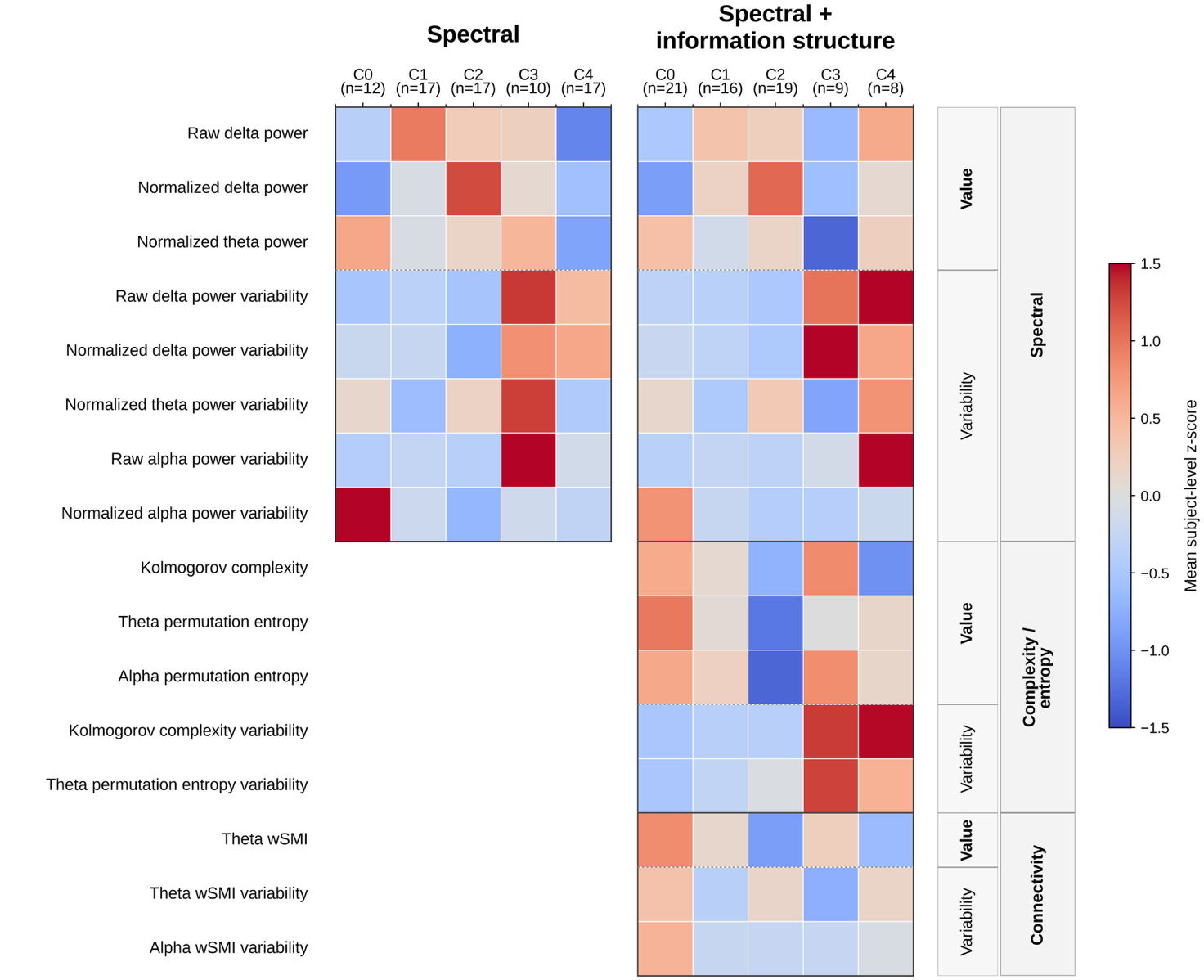
